# Thalamic volume and Alzheimer’s disease classification in ADNI: a hypothesis-generating MRI–genetics analysis under class-imbalance correction

**DOI:** 10.64898/2026.12.03.26369580

**Authors:** Marco Cecilia, Giorgia Arena, Elena Fusco, Cecilia Galbiati, Soumick Chatterjee, the Alzheimer’s Disease Neuroimaging Initiative

## Abstract

**Background:** Hippocampal atrophy and ventricular enlargement are established MRI markers of Alzheimer’s disease (AD), and most volumetric studies report thalamic atrophy. Clinical cohorts are imbalanced across diagnostic groups, and the way imbalance is handled may change which associations a model shows.

**Objective:** To examine whether thalamic volume contributes to AD classification in ADNI when class imbalance is handled explicitly, and whether selected genetic variants add predictive value.

**Methods:** We analysed a cross-sectional ADNI cohort (*N* = 740) and a genetics subset (*N* = 517). FastSurfer-derived regional volumes were aggregated bilaterally, normalised by intracranial volume and standardised. Multinomial and binary logistic regression models were fitted with nested recursive feature elimination under class weighting, SMOTE oversampling and K-Medoids undersampling.

**Results:** Hippocampal, inferior lateral ventricular and precuneus volumes showed the expected associations with AD. Thalamic volume had a positive coefficient for AD under both resampling strategies but not under class weighting, and an unadjusted comparison showed nominally larger thalamic volumes in AD than in cognitively normal participants (Wilcoxon rank-sum test, *p* = 0.015). Adding *APOE* and rs3851179 raised mean cross-validated accuracy from 0.534 (95% CI 0.527–0.542) to 0.612 (95% CI 0.603–0.622).

**Conclusions:** Coefficient *p*-values from resampled models are descriptive, and the models were not adjusted for demographic or acquisition covariates. Given consistent reports of thalamic atrophy, a methodological origin of the thalamic signal is the more likely. The handling of class imbalance can decide which associations a clinical cohort appears to contain.

## 1 Introduction

Alzheimer’s disease (AD) is a progressive neurodegenerative disorder with a long preclinical phase in which pathology accumulates before overt cognitive symptoms appear. Clinically, individuals typically progress from a cognitively normal (CN) state to mild cognitive impairment (MCI) and eventually to dementia. Identifying the neuroanatomical alterations associated with these stages remains important for diagnosis and disease monitoring.

Structural magnetic resonance imaging (MRI) is a cornerstone of AD research because it provides quantitative measures of brain atrophy. Established markers include hippocampal volume loss, ventricular enlargement and cortical atrophy.^1^ These markers separate CN from AD well at the group level, but the overlap between CN and MCI is substantial, which has motivated interest in additional regions and in multimodal approaches.

The thalamus is a hub of cognitive and memory-related networks, and thalamic pathology has been argued to contribute to memory loss early in AD.^2^ Volumetric studies have consistently reported smaller thalamic volume in AD, and often already in MCI,^3,4^ and nucleus-level segmentation of ADNI scans found atrophy of several thalamic nuclei in MCI and AD.^5^ At the same time, neuroinflammation is an established component of AD pathophysiology,^6^ and increases in cortical thickness and caudate volume preceding atrophy have been described in presymptomatic and preclinical stages.^7,8^ Regional volume therefore need not decline monotonically over the whole disease course.

A separate, methodological difficulty is that clinical cohorts such as the Alzheimer’s Disease Neuroimaging Initiative (ADNI) are imbalanced across diagnostic groups. The way imbalance is handled (weighting, oversampling or undersampling) changes the data on which a model is fitted, and with it the coefficients and their nominal significance. For risk prediction with logistic regression, undersampling, oversampling and SMOTE have been shown to produce miscalibrated probabilities without improving discrimination.^9^ Their effect on which predictors appear associated with the outcome has received less attention, although it is this reading of the coefficients that drives biological interpretation.

In this study we reanalyse MRI and genetic data from ADNI with a focus on thalamic volumetry (Figure 1). Our contributions are:

**Figure 1.**
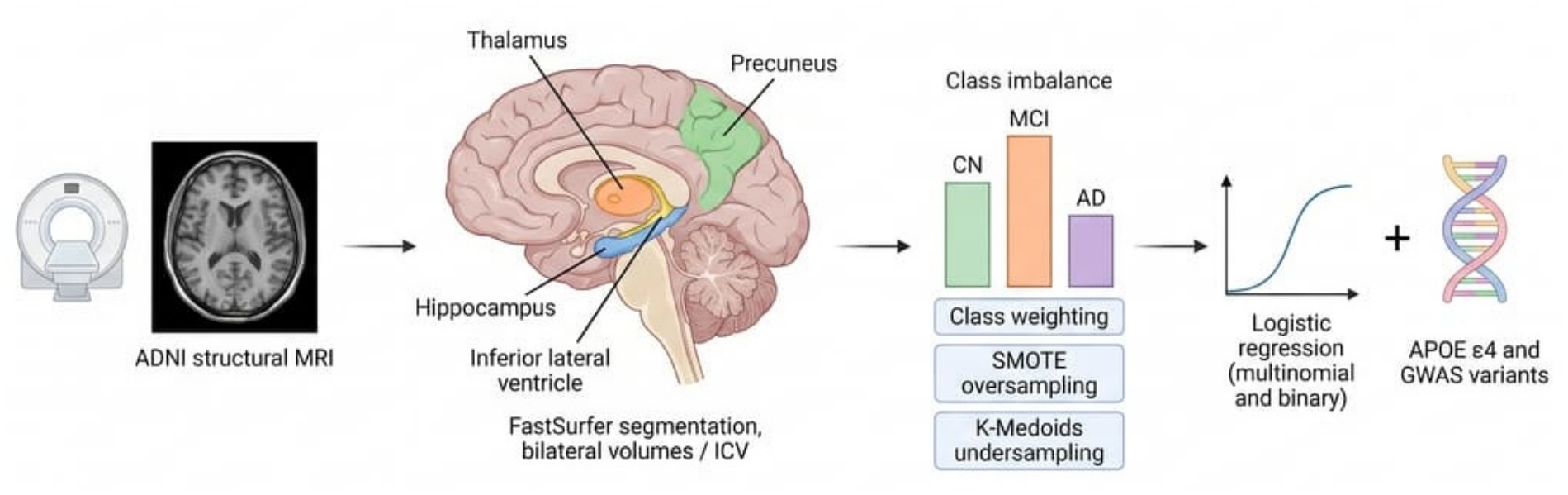
Study overview. Structural MRI from ADNI is segmented with FastSurfer; bilateral, ICV-normalised volumes enter logistic regression models fitted under three ways of handling class imbalance, with genetic predictors added in a subset. The anatomy is schematic. Created in BioRender. Chatterjee, S. (2026) https://BioRender.com/t9wo27q

- a comparison of three imbalance-handling strategies (class weighting, SMOTE and K-Medoids undersampling) for multinomial and binary logistic models of diagnosis based on FastSurfer-derived volumes;
- the observation that, alongside canonical markers, thalamic volume carries a positive coefficient for AD under both resampling strategies, which we report as a screening-level, hypothesis-generating signal with explicit caveats on confounding, segmentation quality and the validity of inference after resampling;
- an estimate of the incremental predictive value of *APOE* and a GWAS-derived variant over imaging alone.

### 2 Methods

### 2.1 Dataset

Data were obtained from ADNI, a multicentre longitudinal study collecting neuroimaging, clinical and genetic data.^10,11^ The ADNI data used here were downloaded in March 2025.

Participants were labelled CN, MCI or AD according to ADNI criteria. Diagnostic labels were used as provided by ADNI and were not restricted to biomarker-confirmed AD.

Two analytical cohorts were defined. The primary cross-sectional cohort comprised 740 participants with one observation each. Genetic data (*APOE* genotype and selected single nucleotide polymorphisms, SNPs) were available for 517 of them. In addition, a longitudinal subset of 130 participants with at least four MRI scans within five years of baseline was used exclusively for exploratory longitudinal analyses.

The ADNI tables also contain demographic variables, clinical assessments, cognitive scores and blood-based measures. For this screening analysis the models were deliberately limited to MRI-derived volumetric predictors (plus genetic predictors in the genetics subset). No adjustment for demographic, clinical or acquisition covariates was applied; we treat this as a limitation (Section 4.1).

### 2.2 MRI Processing and Feature Extraction

Structural MRI scans were processed with FastSurfer,^12^ a deep-learning pipeline for cortical and subcortical segmentation whose volume estimates agree closely with those of FreeSurfer^13^ at a fraction of the computation time. The pipeline yields volume estimates for a predefined set of anatomical regions. Segmentation outputs were used as provided; systematic manual quality control and replication with an alternative segmentation workflow were beyond the scope of this analysis.

Before aggregation, left and right volumes of all homologous regions were compared with paired tests corrected for multiple comparisons. Several structures (including hippocampus, thalamus, superior temporal gyrus, insula, precuneus, caudal middle frontal cortex and mammillary bodies) showed statistically significant hemispheric asymmetries at the group level, but the differences were small and unrelated to the questions addressed here, and the key results were qualitatively unchanged when the asymmetries were taken into account. Homologous left and right volumes were therefore summed into bilateral measures, which also avoids inflating the feature space with redundant predictors. To account for differences in head size, each regional volume was divided by total intracranial volume (ICV) and then standardised.

### 2.3 Feature Selection

Features were selected by wrapper-based recursive feature elimination (RFE)^14^ with multinomial logistic regression as the base estimator. To avoid optimistic bias, RFE was nested within cross-validation: in each fold it was re-run on the training partition only, progressively removing the least informative predictors. The features retained for interpretation were those selected most consistently across folds.

### 2.4 Supervised Classification and Class Imbalance

Diagnostic category (CN, MCI, AD) was modelled with multinomial logistic regression on the selected volumetric features, with coefficients interpreted as relative log-odds with respect to a reference category. Because the multinomial models discriminated poorly between CN and MCI, the outcome was also recoded as AD versus non-AD (CN and MCI combined) and binary logistic regression models were fitted with the same features.

The cohort is markedly imbalanced, so three strategies were compared: class weighting, the Synthetic Minority Over-sampling Technique (SMOTE),^15^ and undersampling of the larger classes by K-Medoids clustering.^16^ They were compared primarily in terms of the direction and stability of the coefficients. During cross-validation, balancing was applied to the training partition only to limit information leakage.

#### Scope of inference

Class-imbalance correction changes the effective sampling distribution, and SMOTE also introduces synthetic observations that are not independent of the originals. Wald *p*-values from models fitted to resampled data are therefore reported only as descriptive indicators of within-model feature salience, not as confirmatory hypothesis tests. No correction for multiple comparisons was applied to these values. For the same reason, probabilities predicted by models fitted to balanced data are not calibrated to the prevalence in the cohort.^9^

### 2.5 Unsupervised Analysis

To examine whether regional volumes alone recover clinically meaningful groups, agglomerative hierarchical clustering with Ward’s criterion^17^ and Euclidean distance was applied to the standardised volumetric features, and the dendrogram was cut into two clusters. Agreement between the dendrogram and the original distances was summarised by the cophenetic correlation coefficient. The association between cluster membership and diagnosis was assessed with a chi-square test of independence, and the difference between the volumetric profiles of the clusters with a multivariate analysis of variance (MANOVA).

### 2.6 Genetic Integration

For participants with genotype data (*N* = 517), genetic information was combined with the volumetric features to assess its incremental predictive value. Candidate SNPs were taken from the GWAS Catalog^18^ (trait: Alzheimer’s disease), ranked by reported association *p*-value, and the top-ranking variants were retained. These were intersected with the variants available on the ADNI genotyping platform by matching rs-identifiers with PLINK.^19^ Variants absent from ADNI and variants in the *APOE* locus were excluded, the latter to avoid redundancy with the explicit *APOE* term. The resulting panel was:

- *BIN1* (rs744373), a major AD risk locus;^20,21^
- *EPHA1* (rs11767557, rs11771145), variants associated with reduced AD risk;^22,20^
- *CLU* (rs11136000), a protective variant in the clusterin gene and one of the earliest GWAS findings for late-onset AD;^23,24^
- *PICALM* (rs3851179), in a gene involved in clathrin-mediated endocytosis;^23,22^
- *FERMT2* (rs17125944), a susceptibility locus identified in GWAS meta-analyses;^20,21^
- *ABCA7* (rs3764650), a replicated risk variant.^25,21^

*APOE* was included separately as a binary indicator of *ε*4 carrier status, given its strong and well-established association with AD risk.^26^ Imaging-only and imaging-plus-genetics models were compared by classification accuracy under repeated 10-fold cross-validation (50 repeats).

### 2.7 Longitudinal Modelling

Exploratory longitudinal analyses of the 130-participant subset used linear mixed-effects models with participant-specific random intercepts.

## 3 Results

### 3.1 Cohort Characteristics

The cross-sectional cohort was imbalanced: MCI made up a little over half of the participants, and CN and AD were each considerably smaller (Figure 2a). In the longitudinal subset most participants kept the same diagnosis across visits (Figure 2b). The few diagnostic transitions, together with strong correlations among repeated measures, did not allow reliable inference from the mixed-effects models. This reflects the composition of the available subset rather than a failure of the modelling approach; the longitudinal results were not used for any conclusion and the remainder of the paper is cross-sectional.

**Figure 2.**
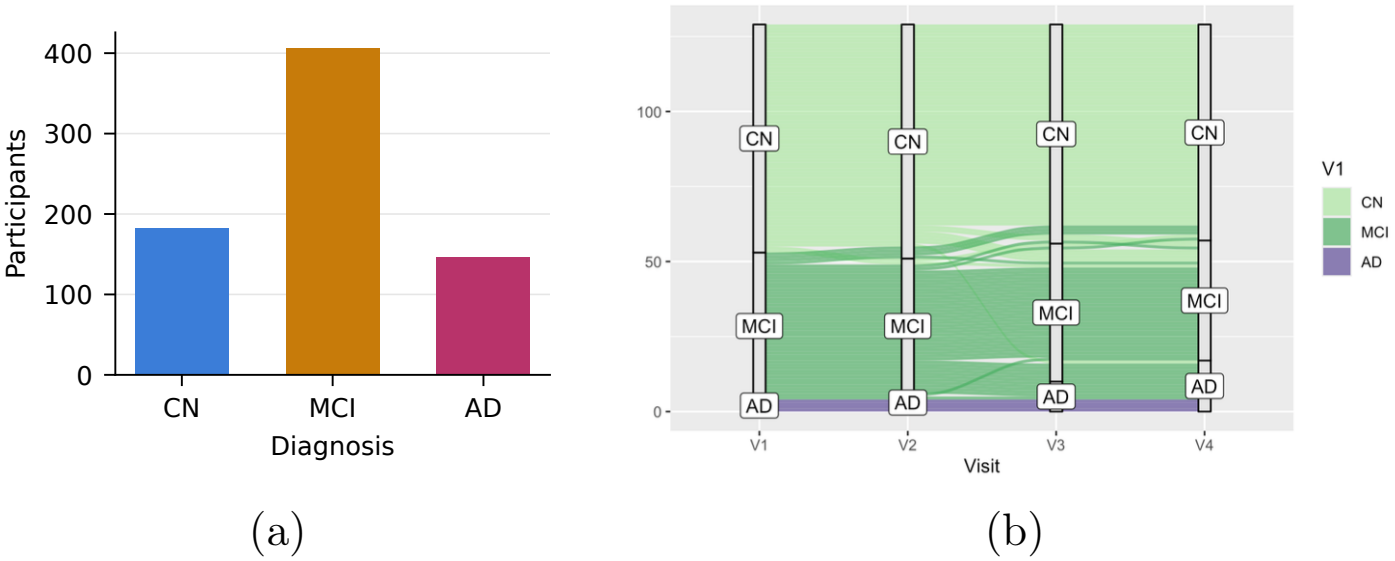
Cohorts. (a) Diagnostic class distribution in the cross-sectional cohort (*N* = 740). (b) Diagnoses over four visits (V1 to V4) in the longitudinal subset (*N* = 130); bands follow participants between visits and are coloured by diagnosis at the first visit.

### 3.2 Supervised Classification

The outcome of the multinomial models depended strongly on how imbalance was handled. With class weights alone the estimates were unstable, whereas SMOTE and K-Medoids balancing gave consistent coefficients. Table 1 lists the Wald *p*-values of the four predictors of main interest in the two balanced multinomial models. In both, reduced hippocampal volume and enlarged inferior lateral ventricles were the most salient correlates of AD, and reduced precuneus volume was also associated with AD. Thalamic volume had a positive coefficient for AD under both SMOTE and K-Medoids balancing. None of the four predictors was consistently salient for MCI; only inferior lateral ventricular volume under SMOTE reached a small *p*-value.

**Table 1:**
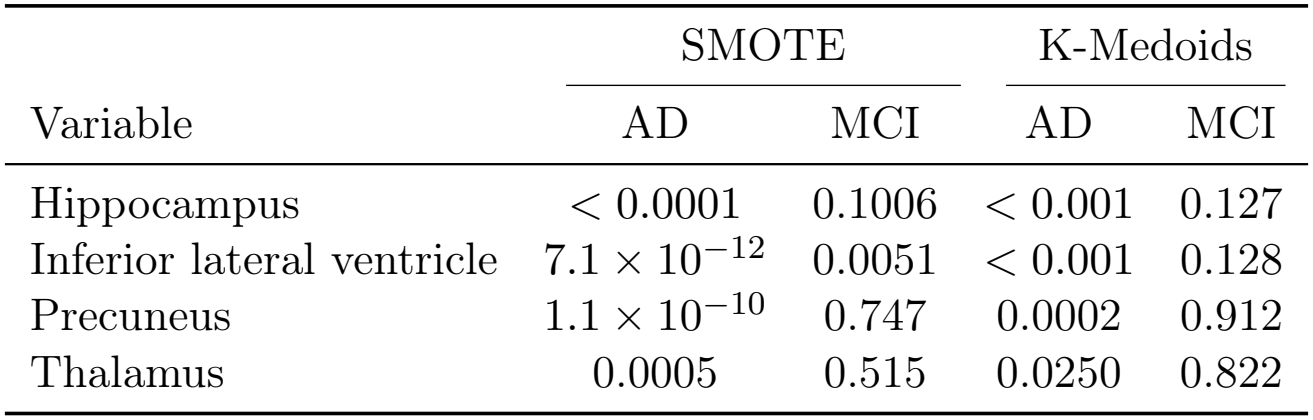
Wald *p*-values in the multinomial logistic models under the two resampling strategies, for the AD and MCI contrasts. Values are descriptive (see Section 2.4, Scope of inference).

|  | SMOTE |  | K-Medoids |  |
| Variable | AD | MCI | AD | MCI |
|---|---|---|---|---|
| Hippocampus | < 0.0001 | 0.1006 | < 0.001 | 0.127 |
| Inferior lateral ventricle | 7.1 × 10<sup>−12</sup> | 0.0051 | < 0.001 | 0.128 |
| Precuneus | 1.1 × 10<sup>−10</sup> | 0.747 | 0.0002 | 0.912 |
| Thalamus | 0.0005 | 0.515 | 0.0250 | 0.822 |

The binary AD versus non-AD models gave the same picture (Table 2). Under SMOTE and K-Medoids balancing, hippocampus, inferior lateral ventricle, precuneus and thalamus all had small *p*-values, as did insula; mammillary body volume had a small *p*-value under SMOTE only. With class weights the picture was different: no predictor approached nominal significance, not even hippocampal volume (*p* = 0.61). Since hippocampal atrophy is the best-established structural marker of AD,^1^ we read the class-weighted Wald statistics as uninformative in this setting rather than as evidence of no association. The converse caveat applies to the resampled models, in which resampling can make *p*-values anti-conservative. Both points bear on the thalamic signal, which is present under both resampling strategies and absent under class weighting.

**Table 2:**
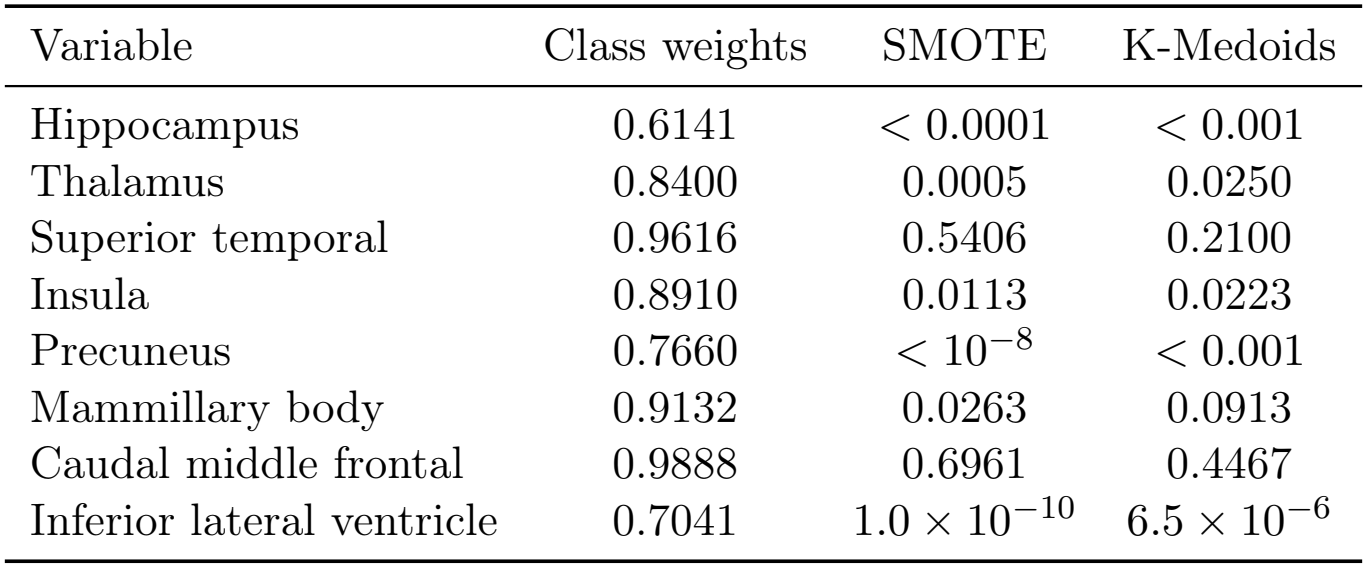
Wald *p*-values for the selected features in the binary AD versus non-AD logistic models under the three imbalance-handling strategies. Values for the resampled models are descriptive (see Section 2.4, Scope of inference).

| Variable | Class weights | SMOTE | K-Medoids |
|---|---|---|---|
| Hippocampus | 0.6141 | < 0.0001 | < 0.001 |
| Thalamus | 0.8400 | 0.0005 | 0.0250 |
| Superior temporal | 0.9616 | 0.5406 | 0.2100 |
| Insula | 0.8910 | 0.0113 | 0.0223 |
| Precuneus | 0.7660 | < 10<sup>−8</sup> | < 0.001 |
| Mammillary body | 0.9132 | 0.0263 | 0.0913 |
| Caudal middle frontal | 0.9888 | 0.6961 | 0.4467 |
| Inferior lateral ventricle | 0.7041 | 1.0 × 10<sup>−10</sup> | 6.5 × 10<sup>−6</sup> |

### 3.3 Regional Effects

Figure 3 shows the model-implied probability of each diagnosis as a function of standardised regional volume. The canonical markers behave as expected. As hippocampal volume increases, the predicted probability of AD falls steeply while that of CN rises. For the inferior lateral ventricle the pattern is reversed: larger volumes go with a higher predicted probability of AD and a lower probability of CN. Larger precuneus volume is associated with a lower predicted probability of AD, with almost identical curves for CN and MCI.

**Figure 3.**
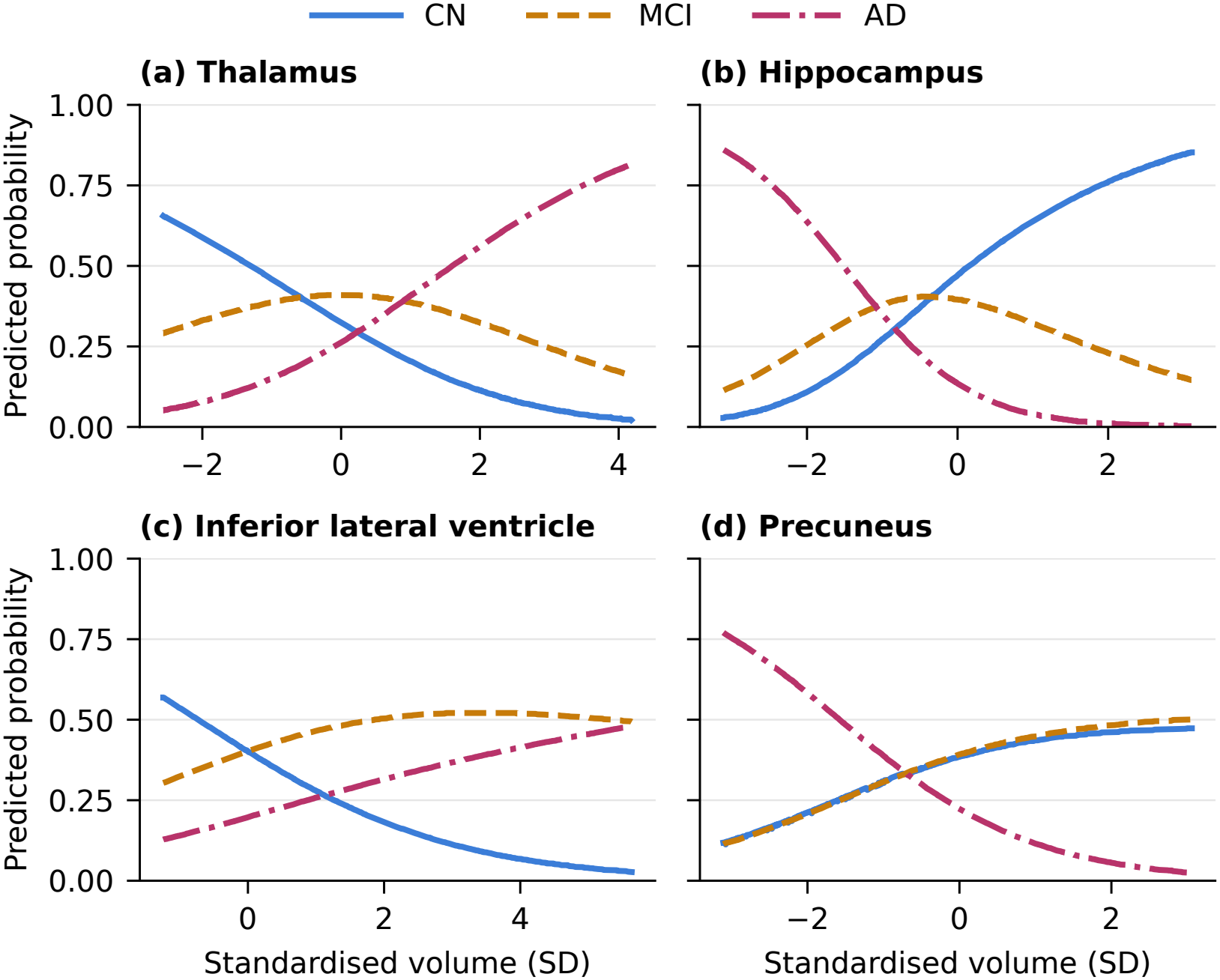
Predicted probability of each diagnosis from the multinomial logistic model as a function of standardised, ICV-normalised bilateral volume. Probabilities from models fitted to balanced data are not calibrated to cohort prevalence, so the direction and shape of the curves are the quantities of interest.

The thalamus departs from the atrophy pattern of hippocampus and precuneus. With increasing thalamic volume the predicted probability of AD rises monotonically and that of CN falls, while the MCI curve is shallow and peaks near the cohort mean (Figure 3a). It thus shares the sign of the inferior lateral ventricle rather than that of the grey-matter structures. Its slope for AD is shallower than that of the hippocampus, in line with the ordering of the *p*-values in Tables 1 and 2. These curves come from multivariable models over the selected volumetric predictors, without adjustment for demographic or acquisition covariates; they describe the fitted model and are not statements of causal effect or clinical utility.

### 3.4 Descriptive Checks on the Thalamic Signal

To check that the direction of the thalamic coefficient was not specific to resampled training sets, ICV-normalised thalamic volume was compared between AD and CN participants in the original, unbalanced cohort. Thalamic volume was nominally larger in AD (Wilcoxon rank-sum test, *p* = 0.015). The comparison is unadjusted for confounders and was made after model-driven feature selection, so it is descriptive rather than confirmatory.

If the thalamic signal were produced by ventricular enlargement distorting the thalamic segmentation, the relation between thalamic and ventricular volume would be expected to differ between diagnostic groups. The correlation between thalamic and inferior lateral ventricular volume was negative, nominally significant (*p <* 0.05) and of similar size in CN (*r* = − 0.37) and AD (*r* = − 0.40). This does not point to such an artefact, although it cannot exclude segmentation bias in general.

### 3.5 Unsupervised Analysis

The two-cluster solution is shown in Figure 4. With a cophenetic correlation coefficient of 0.43, the dendrogram preserves the original pairwise distances only modestly. Cluster membership was nevertheless associated with diagnosis (*χ*^2^(2) = 27.98, *p* = 8.4 *×* 10^−7^): the clustering separated AD from a combined CN–MCI group but did not distinguish CN from MCI.

**Figure 4.**
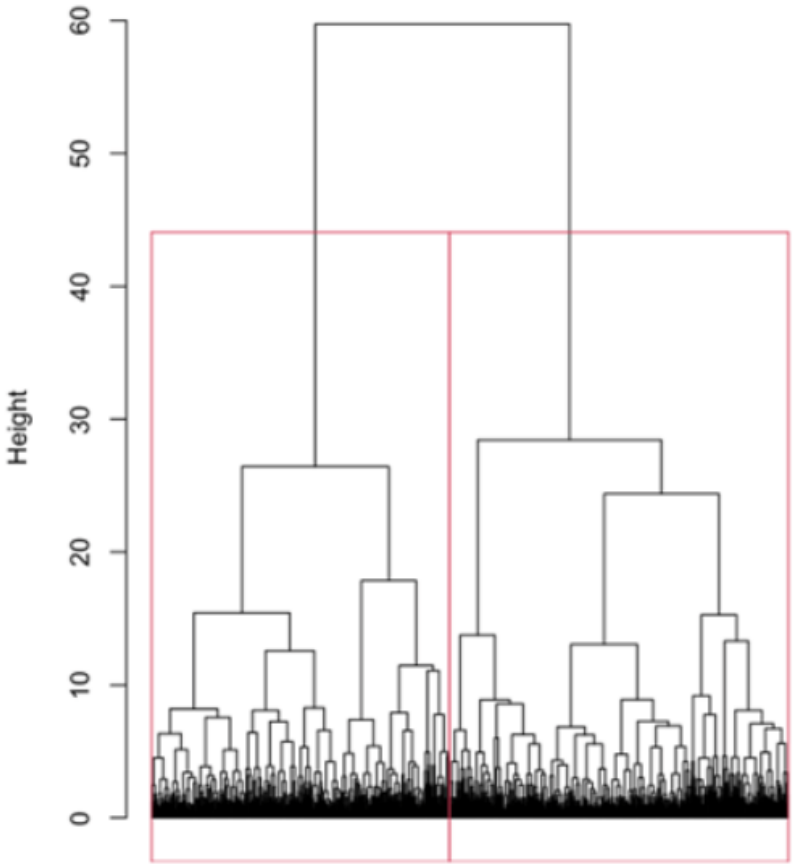
Dendrogram of the hierarchical clustering (Ward’s criterion, Euclidean distance) of participants on standardised volumetric features. Boxes mark the two-cluster solution.

The volumetric profiles of the two clusters differed (Wilks’ Λ = 0.42, *p <* 2.2 *×* 10^−16^; Pillai’s trace = 0.58, *p <* 2.2 *×* 10^−16^). Multivariate normality and homogeneity of covariance matrices were violated; Pillai’s trace is the MANOVA statistic most robust to such violations.^27^ As the clusters were derived from the same features, a difference between them is expected by construction, and the MANOVA describes the strength of the separation rather than testing an independent hypothesis.

## 3.6 Genetic Integration

In the genetics subset, repeated 10-fold cross-validation (50 repeats) gave a mean classification accuracy of 0.534 (95% CI [0.527, 0.542]) for the imaging-only baseline and 0.612 (95% CI [0.603, 0.622]) after adding *APOE* and rs3851179 (*PICALM* ; coded by the A allele). Results for the other variants of the panel are not reported here. The two models were evaluated under the same cross-validation scheme, so the difference between them indicates incremental predictive value of the genetic terms beyond imaging in this subset. More caution is needed with the absolute values. MCI makes up a little over half of the full cohort (Figure 2a), so if the subset has similar proportions, an accuracy of 0.534 is no better than always predicting the largest class. The intervals summarise variability of the cross-validated estimate and do not account for dependence between resamples, accuracy was the only metric, and population structure and other sources of genetic confounding were not modelled.

## 4 Discussion

This analysis recovers well-established structural MRI markers of AD: smaller hippocampal volume, larger inferior lateral ventricles and smaller precuneus volume.^1^ They were the most salient predictors of AD in every balanced model, which supports the face validity of the pipeline.

The comparison of balancing strategies is itself informative. With class weights the Wald statistics were flat for every predictor, including the hippocampus, whereas SMOTE oversampling and K-Medoids undersampling produced stable coefficients with small *p*-values. Imbalance handling is therefore not a neutral preprocessing choice in a cohort of this kind, because it can decide which associations become visible. For the same reason, an association seen only after resampling cannot be taken at face value. Earlier work showed that imbalance corrections distort the predicted probabilities of logistic models without improving discrimination, and concluded that outcome imbalance is not a problem in itself.^9^ The present data extend that warning from prediction to interpretation: the correction also changes which predictors look associated with the outcome.

Against this background, the unexpected observation is the positive association between thalamic volume and AD under both resampling strategies. It runs against the prevailing literature, in which thalamic volume is reduced in MCI and AD^3,4^ and thalamic pathology is considered part of the early disease process.^2^ Two families of explanation should be distinguished.

The first is methodological, and we consider it the more likely. Nucleus-level segmentation of ADNI scans found smaller anteroventral, mediodorsal and pulvinar nuclei in late MCI and AD than in controls;^5^ a whole-thalamus signal of opposite sign in the same initiative is more readily explained by method than by biology. The models were not adjusted for age, sex, education, site, scanner or field strength, any of which can differ between diagnostic groups and affect regional volumes. ICV normalisation by division is one of several possible corrections, and the choice of correction is known to change regional group differences in ageing and AD.^28^ The coefficient is conditional on the other volumetric predictors, although the unadjusted AD versus CN comparison pointed in the same direction. Subcortical segmentation next to enlarged ventricles is demanding, and no systematic quality control was performed. Finally, SMOTE generates synthetic observations and may introduce artificial structure; the agreement with K-Medoids undersampling, which retains only real observations, makes a pure SMOTE artefact less likely but does not remove the dependence on resampling.

The second is biological and remains speculative. ADNI enrols participants with mild AD,^10^ so the AD group represents early clinical disease. Neuroinflammation accompanies AD pathology,^6^ and increased cortical thickness and caudate volume preceding atrophy have been reported in presymptomatic mutation carriers and in preclinical AD.^7,8^ If the thalamic signal survives covariate adjustment, quality control and external replication, a stage-dependent process of this kind (for example an inflammatory or gliotic response) would be one candidate explanation. Those reports, however, concern stages earlier than clinical AD and structures other than the thalamus, and the present cross-sectional data cannot establish a trajectory.

Adding *APOE ε*4 carrier status and rs3851179 improved cross-validated accuracy in the genetics subset. This agrees with the established role of *APOE* in AD risk^26^ and with the GWAS evidence for *PICALM*.^23^ Genotyping is inexpensive and non-invasive, so combining it with MRI-derived volumes is a practical route towards risk stratification, but the gain reported here needs confirmation with ancestry-adjusted models and imbalance-aware performance metrics.

### 4.1 Limitations

First, the primary analysis is cross-sectional and cannot establish temporal trajectories or causal relationships; the longitudinal subset was too small and too stable diagnostically to help. Second, although volumes were ICV-normalised, the models did not adjust for demographic and acquisition covariates (such as age, sex, education, site, scanner or field strength), which may confound regional volumetric differences. Third, *p*-values from resampled models are not valid confirmatory tests, were not corrected for multiple comparisons, and are reported descriptively; under class weighting the thalamic association was not observed. Fourth, segmentation-derived volumes are sensitive to image quality and pipeline-specific biases, and neither systematic quality control nor replication with an alternative segmentation workflow was carried out. Fifth, diagnoses were clinical and not biomarker-confirmed. Sixth, the genetic analysis addressed incremental predictive value only, used accuracy as its sole metric, and did not model population structure. Finally, all findings come from a single cohort without external validation.

### 4.2 Future Directions

Four steps follow directly. Covariate-adjusted models with systematic segmentation quality control should establish whether the signal persists at all. Analyses of thalamic subnuclei would show whether it is localised or global. Multimodal validation with PET and with inflammatory or amyloid-related biomarkers could help to separate neurodegenerative from neuroinflammatory contributions. Replication in independent cohorts with different recruitment strategies, and longitudinal designs that capture within-subject change in early disease, are needed to determine whether any thalamic enlargement precedes, accompanies or predicts later atrophy.

## 5 Conclusion

This screening analysis of FastSurfer-derived ADNI volumetry recovers the canonical structural markers of Alzheimer’s disease and identifies a candidate thalamic signal: a positive coefficient for AD in logistic models fitted after SMOTE oversampling or K-Medoids undersampling, which is not seen under class weighting. *APOE* and rs3851179 added predictive value over imaging alone in the genetics subset. The thalamic observation is hypothesis-generating, and on present evidence a methodological origin is the more likely. Covariate-adjusted modelling, segmentation quality control and external replication come before any biological interpretation. Whatever their outcome, the handling of class imbalance decided here which associations were seen.

## Data Availability

The data used in this study are available from ADNI (adni.loni.usc.edu) to qualified researchers upon application.

https://adni.loni.usc.edu

## Acknowledgements

Data collection and sharing for this project was funded by the Alzheimer’s Disease Neuroimaging Initiative (ADNI) (National Institutes of Health Grant U01 AG024904) and DOD ADNI (Department of Defense award number W81XWH-12-2-0012). ADNI is funded by the National Institute on Aging and the National Institute of Biomedical Imaging and Bioengineering, and through contributions from private partners facilitated by the Foundation for the National Institutes of Health. ADNI data are disseminated by the Laboratory for Neuro Imaging at the University of Southern California.

## Statements and Declarations

### Ethical considerations

This study is a secondary analysis of de-identified data from ADNI, which was approved by the institutional review boards of the participating sites.

### Consent to participate

Written informed consent was obtained from all ADNI participants by the ADNI sites.

### Consent for publication

Not applicable; no individual participant data are reported.

### Declaration of generative AI and AI-assisted technologies

During the preparation of this work, the authors used Claude (Anthropic) for language editing and to generate Figure 1 using BioRender. After using this tool, the authors reviewed and edited the content as needed and take full responsibility for the content of the article.

